# Clinical and functional evaluation of UNC79-related neurodevelopmental disorders

**DOI:** 10.64898/2026.12.02.26368493

**Authors:** Natasja Jacobsen, Hendrik Harms, Ismail A. Ibrahim, Ann Sofie Ploug, Isabelle An, Boris Keren, Lucas Willy Gauthier, Ana S.A. Cohen, Susan R. Starling, Bonnie R. Sullivan, Amelle Shillington, Sylvia Redon, Gerald Le Gac, Elise Sacaze, Marwan Shinawi, Sheng Luo, Jie Wang, Yosra Halleb, Paul Gueguen, Caroline Racine, Ange-Line Bruel, Aude Beyens, Bert Callewaert, Cyril Mignot, Caroline Sevin, Inge M. M. Lakeman, Esther Nibbeling, Carol Saunders, Dihong Zhou, Kendra Engleman, Shivarajan M. Amudhavalli, Gaetan Lesca, Caroline Demily, Khrystyna Shchubelka, Lily Loughman, Lucy H. Coulter, Ingrid E. Scheffer, Wei-Ping Liao, Christina D. Fenger, Stephan Alexander Pless, Allan Bayat

## Abstract

Together with UNC80 and FAM155A, UNC79 is an auxiliary protein that assembles with the pore-forming subunit NALCN (Na^+^ leak channel nonselective) to form the NALCN channelosome that facilitates depolarizing sodium leak current in various cell types, thereby contributing to circadian rhythms, respiration, locomotion, and sleep. More than 80 unique variants in *NALCN* and *UNC80* have been linked to severe neurodevelopmental syndromes. By contrast, only very few patients with variants in *UNC79* have been reported, and characterization of their impact on function of the NALCN channelosome is lacking. We initially identified a cohort of 28 patients with neurodevelopmental disorders and carrying mono- or biallelic *UNC79* variants. We functionally characterized 20 variants identified in these patients using two-electrode voltage-clamp electrophysiology. *UNC79* missense variants displayed either wild-type-like function or moderate loss-of-function. Truncating nonsense and frame-shift variants lead to pronounced loss-of-function, but this was alleviated if truncating variants were co-expressed with wild-type UNC79 or if most of the UNC79 protein was retained. This work was complemented by computational tools and enabled us to classify 22 variants as likely pathogenic. Focusing on these patients, we describe clinical features of *UNC79*-related neurodevelopmental disorders. All 22 patients showed early neurodevelopmental abnormalities, with intellectual disability or global developmental impairment in 15/22 (68%), ranging from mild (7/22) to moderate-severe (6/22) and severe–profound (2/22), while six remained unclassified; speech delay was present in 15/22 (68%) and developmental regression in 9/22 (41%). Behavioural features were frequent (16/22, 73%), including autism spectrum disorder or traits in 13/22 (59%), and epilepsy occurred in 7/22 (32%). Overall, we provide a combined functional and clinical description of the currently largest cohort of patients with *UNC79*-related neurodevelopmental disorders. We anticipate that this will aid future studies to further refine both clinical characteristics and genotype-phenotype correlations of *NALCN*-related disorders.

## Introduction

UNC79, together with UNC80, FAM155A, and the pore-forming subunit NALCN (Na^+^ leak channel nonselective) forms the NALCN channelosome.^1–5^ When assembled, this channelosome facilitates a depolarizing sodium leak current in various cell types, especially in neurons.^6^ This serves to regulate cellular excitability and crucially contributes to various physiological functions, such as locomotion, breathing, and sleep.^7^

Since the first report in 2013,^8^ more than 80 rare and unique *NALCN* and *UNC80* variants have been associated with two neurodevelopmental syndromes that, while overlapping in certain clinical features, remain distinct entities^7,9^: Heterozygous *de novo NALCN* variants, most of which are missense and cluster around the pore-forming region, have been identified as the cause of CLIFAHDD (Congenital Contractures of the Limbs and Face, Hypotonia, and Developmental Delay; OMIM #616226).^7,10^ By contrast, homozygous *NALCN* variants, typically truncating nonsense or frameshift variants, have been associated with IHPRF1, while homozygous variants in *UNC80* are linked to IHPRF2 (Infantile Hypotonia with Psychomotor Retardation and Characteristic Facies; OMIM #615419 and #616801, respectively).^7,8,11^ Although CLIFAHDD and IHPRF1/2 share common features such as neurodevelopmental delay, intellectual disability, and hypotonia, more recent studies have delineated distinct phenotypic characteristics.^9^ For instance, distal arthrogryposis and episodic ataxia appear to be unique to CLIFAHDD, whereas epilepsy and failure to thrive are more frequently observed in IHPRF1/2. Furthermore, multiple studies have characterized the functional impact of these variants on the NALCN channelosome by means of electrophysiology.^1,3,12–14^ CLIFAHDD-variants were found to predominantly cause a gain-of-function (GoF), likely by destabilizing the closed state of the channel. IHPRF-related variants either displayed a loss-of-function (LoF, IHPRF1) or, in the case of UNC80 missense variants, wild-type (WT)-like function (IHPRF2), at least in heterologous expression in *Xenopus laevis* oocytes.

By contrast, an *UNC79*-related neurodevelopmental disorder was first reported in 2023, when six individuals with heterozygous *UNC79* variants were described as presenting with neurodevelopmental disorders.^15^ The clinical manifestations in these patients were generally milder than those observed in CLIFAHDD and IHPRF1/2. Bayat *et al*.^15^ also employed genetic manipulations in *Drosophila* and mice to investigate causal relationships between *UNC79* variants and disease pathology and demonstrated that *UNC79* haploinsufficiency in mice leads to mild neurological phenotypes. However, *in vitro* electrophysiological characterization of *UNC79* variants in heterologous expression systems has not yet been performed, leaving open the question if these variants mechanistically contribute to disease in a similar manner to variants in the pore-forming NALCN protein.

In this study, we assembled a large cohort of 28 patients diagnosed with neurodevelopmental disorders that carry mono- or biallelic *UNC79* variants. We functionally assessed 20 of these variants by heterologous expression in *Xenopus laevis* oocytes and evaluated their effects on NALCN channelosome function using two-electrode voltage-clamp (TEVC), providing the first electrophysiological characterization of *UNC79* patient variants. We compared patient-derived *UNC79* missense variants with *UNC79* variants commonly found in the general population, which were used to establish baseline variability. Relative to these baseline variants, the patient-derived missense variants exhibited either mild-to-moderate LoF phenotypes or activity comparable to WT. By contrast, nonsense and frameshift variants resulted in pronounced LoF unless the majority of the *UNC79* protein remained intact, although this was alleviated when co-expressed with WT UNC79 in a quasi-heterozygous condition. Integrating these functional data with *in silico* prediction tools, we classified 22 variants as likely pathogenic. Based on this classification, we describe the clinical features of what constitutes the second and largest reported cohort of patients with *UNC79*-related neurodevelopmental disorders.

## Methods

### Study cohort

Patients were identified through GeneMatcher^16^ or an international network of Epilepsy and Genetics departments. We also contacted the healthcare providers of previously published patients to collect new or updated clinical information or used that previously reported in the literature. Clinical and genetic details were then collected via a standardized proforma from their clinicians or caregivers and included data on the age of seizure onset and offset, seizure semiology, developmental trajectory, medical history, physical examination, electroencephalography (EEG), and neuroimaging. Genetic diagnosis was established using different approaches across the cohort; the specific genetic testing method for each patient is provided in Table 1. The study was approved by the local ethics committees. The study complies with the principles laid out in the Declaration of Helsinki. As all probands were minors or had cognitive impairment, their parents or legal guardians provided written informed consent.

Developmental and cognitive levels were based on formal and functional assessments and were classified as per the Diagnostic and Statistical Manual of Mental Disorders 5^th^ edition. Developmental delay (DD) was classified as mild, moderate, severe, or profound in children with age of 5 years or younger. Patients with age of 6 years or older were classified as having mild, moderate, severe, or profound intellectual disability (ID). An anti-seizure medication (ASM) was considered effective if the patient achieved a >50% reduction in seizures for a period of greater than 6 months. The patient was considered to have refractory epilepsy if they had failed to become seizure free for at least 12 consecutive months despite two adequate trials with ASMs. The seizure and epilepsy types were classified according to the International League Against Epilepsy classification.^17–21^ Patients were classified as having a developmental and epileptic encephalopathy (DEE) if there was evidence that seizures and/or interictal EEG abnormality negatively impacted development (i.e., epileptic encephalopathy) or intellectual disability and epilepsy (ID+E) if they had developmental impairment and seizures but no evidence of an epileptic encephalopathy (20). Specific epilepsy syndromes were classified according to the diagnostic criteria on the ILAE new classification.^19–21^ If a particular epilepsy syndrome could not be identified, then each patient was classified as focal, generalized, or combined DEE or ID+ focal, generalized, or combined epilepsy.

### Variant analysis

All the variants were annotated using the RefSeq: NM_001395159.1/Ensembl:ENST00000695012.1 (MANE) transcript of *UNC79* ([GRCh38/hg38]: chr14:93333182-93707876). Where possible, we predicted the functional alteration of variants using REVEL,^22,23^ CADD v.1.7,^24^ and ClinPred (http://grch37.ensembl.org/Homo_sapiens/Tools/VEP)^25^. The splicing effect of the splice-site variant was predicted using splice prediction programs SpliceAI (https://spliceailookup.broadinstitute.org)^26^. Genome Aggregation Database v.4.1.0^27^ was employed to check the presence of the variants in control populations, and ClinVar (2025.4) and the Human Gene Mutation Database (HGMD 2025.4) was used to check for the presence of the variants in patient cohorts. All the variants were described according to HGVS-nomenclature recommendations using Mutalyzer software (https://mutalyzer.nl/). All variants were classified according to the 2015 American College of Medical Genetics and Genomics (ACMG) and the Association for Molecular Pathology (AMP) guidelines^28^ and the refinements performed by the Clinical Genome Resource (ClinGen) sequence variant interpretation working group,^29–31^ https://clinicalgenome.org/working-groups/sequence-variant-interpretation/ (PVS1: Recommendations for Interpreting the Loss of Function PVS1 ACMG/AMP Variant Criteria; PVS1, PS1, PP3, BP4, BP7: Application of the ACMG/AMP Framework to Capture Evidence Relevant to Predicted and Observed Impact on Splicing: Recommendations from the ClinGen SVI Splicing Subgroup; PS2/PM6: Recommendation for de novo PS2 and PM6 ACMG/AMP criteria (Version 1.1); PS3/BS3: Recommendations for application of the functional evidence PS3/BS3 criterion using the ACMG/AMP sequence variant interpretation framework; PM3: Recommendation for in trans Criterion PM3 (Version 1.0); PP3/BP4: Calibration of computational tools for missense variant pathogenicity classification and ClinGen recommendations for PP3/BP4) as well as according to the ACGS Best Practice Guidelines for Variant Classification in Rare Disease 2024.

### Functional methods

#### Molecular Biology

Patient variants of *UNC79* were generated by site-directed mutagenesis with custom primers (Sigma Aldrich) and the Q5® Site-Directed Mutagenesis Kit (New England Biolabs). Constructs were verified by Sanger and whole plasmid sequencing (Eurofins Genomics). For heterologous expression in *Xenopus laevis* oocytes, capped mRNA was transcribed from XbaI-linearized plasmids using the T7 mMessage mMachine Kit (Thermo Fisher).

#### Two-Electrode Voltage Clamp

Adult female *Xenopus laevis* were anesthetized with 0.3% tricaine, and ovarian lobes were surgically removed by authorized personnel in accordance with national guidelines. Oocytes were isolated by digestion with collagenase (1 mg/mL in OR2: 82.5 mM NaCl, 2 mM KCl, 1 mM MgCl₂, 5 mM HEPES) and stored in OR2 at 18 °C. Healthy stage V–VI oocytes were selected and defolliculated before injection. mRNA of each component of the NALCN channelosome (NALCN, UNC79 WT or patient variant, UNC80, and FAM155A) were combined for a final concentration of 200 ng/µL per construct. Injections of the channelosome (32 nL/oocyte) were delivered into the equatorial region using a Nanoliter 2020 injector (World Precision Instruments). Oocytes were incubated at 18 °C (rotating at 140 rmp) for 5 days in ND96 medium with antibiotics (96 mM NaCl, 2 mM KCl, 1 mM MgCl₂, 1.8 mM CaCl₂, 5 mM HEPES, 2.5 mM pyruvate, 0.5 mM theophylline, 50 µg/mL gentamicin and tetracycline).

Microelectrodes (borosilicate glass, 1.2 mm OD, 0.94 mm ID, Harvard Apparatus) were pulled on a P-1000 puller (Sutter Instruments), filled with 3 M KCl, and connected to an OC-725C Oocyte Clamp amplifier (Warner Instrument Corp). Oocytes were placed in a perfused recording chamber with a buffer volume of 50–100 µL and clamped at 0 mV. A voltage step protocol from +80 mV to –100 mV (20 mV intervals) was applied. Recordings were performed in both ND96 (96 mM NaCl, 2 mM KCl, 1 mM MgCl₂, 1.8 mM CaCl₂, 5 mM HEPES, pH 7.4) and Ca²⁺/Mg²⁺-free ND96 (96 mM NaCl, 2 mM KCl, 1.8 mM BaCl₂, 5 mM HEPES, pH 7.4). Currents were filtered (Hum Bug 50/60 Hz eliminator, Quest Scientific), sampled at 10 kHz, and acquired using pClamp software version V10.7 (Axon™ Digidata® 1550 digitizer, Molecular Devices).

#### Data and Statistical Analysis

TEVC recordings were analyzed in Clampfit V11.2.1 (Molecular Devices). Raw traces were low-pass filtered at 500 Hz with an 8-pole Bessel filter, and representative traces were subjected to data reduction by a factor of 5 (substitute average) for display. Data for analysis was extracted from the voltage step to -60 mV for area under the curve (AUC) and maximal current (*I*_max_) within the 230–1220 ms time window. In addition to the extracted AUC and *I*_max_, missense variants were further analyzed by comparing recordings obtained in ND96 and Ca²⁺/Mg²⁺-free ND96 to determine the +/-ratio of *I*_max_. Current traces were additionally separated into instantaneous current, *I*_inst_ (230-250 ms) and steady-state current, *I*_ss_ (1200-1220 ms), and the ratio between these components was calculated as *I*_ss_/*I*_inst_. Data was analyzed in GraphPad Prism (v.10.4.2 (324)). Currents from UNC79 patient variants were normalized to the corresponding WT recorded in the same batch. Box and whisker plots display the median, quartiles, and full data range (min-max), based on data from at least two independent batches of *Xenopus laevis* oocytes. Statistical analyses were performed using one-way ANOVA followed by Dunnett’s multiple comparisons test against WT from the same recording days; comparisons between UNC79 Δ14 and WT were assessed using an unpaired t-test. Figures were prepared using Affinity Designer 2 (v.2.6.5.3782).

## Results

We initially identified 28 patients with a neurodevelopmental disorder that carried either heterozygous, homozygous or compound-heterozygous *UNC79* variants. Majority of patients underwent trio whole-exome or whole-genome sequencing and 28 patients carried a total of 28 unique variants (five nonsense and nine frame shift variants, one intragenic copy number variant, and 13 missense variants, one of which is also commonly found in the general population according to gnomAD). Of these 28, we selected all missense variants and a subset of nonsense and frameshift variants, based on their distribution throughout the UNC79 protein, for functional testing, resulting in a set of 20 variants (see 3.1). This also included two variants that had been previously reported,^15^ but not functionally characterized. Additionally, computational testing was performed on all variants (see 3.2.). Only patients that carried variants that were identified as LoF based on electrophysiological testing (defined as presenting functional parameters significantly different from WT) or were classified as likely pathogenic/pathogenic according to the refined ACMG/AMP guidelines (https://clinicalgenome.org/working-groups/sequence-variant-interpretation/)^28–31^ and the ACGS Best Practice Guidelines for Rare Disease 2024 were then included for the clinical description (see 3.3.).

### Functional results

To characterize the impact of *UNC79* variants on the function of the NALCN channelosome, we expressed them together with NALCN, UNC80, and FAM155A in *Xenopus laevis* oocytes and tested the electrophysiological properties using two-electrode voltage-clamp (TEVC). For this, all 20 *UNC79* variants were mapped onto the same canonical protein sequence (UniProt Q9P2D8-1 UNC79_HUMAN (2635 a.a.); amino acid exchanges described throughout are based on this) using sequence alignments and introduced on the DNA level via site-directed mutagenesis.

#### UNC79 missense variants impact channelosome function to varying degrees

Before characterizing patient variants, we first sought to validate our methodological approach according to ACMG guidelines, similar to our recent work on *NALCN* patient variants.^14^ To this end we selected four *UNC79* variants reported to be common in the general population from gnomAD (v.4.1.0) based on their allele frequencies (>0.001; in parentheses for each variant) (Q9P2D8-1/ENSP00000376858.2): R110C (0.0011; note that this variant is seen once in homozygous state in gnomAD, but also found compound-heterozygously in one patient), V1597A (0.1691), V1670I (0.4833), and I2014V (0.0046). For characterizing the function of the NALCN channelosome by TEVC, we initially used two parameters: I) the maximum inward current elicited by a voltage step from 0 mV to –60 mV (*I*_max_) and II) the overall amount of charge passing through the channel during a 1 s voltage step from 0 mV to –60 mV (AUC). In homozygous condition, the common variants displayed generally WT-like function (see Fig. 1B-C), with only minor reductions in AUC for one of the tested variants (V1670I). Interestingly, the R110C common variant was also found in one patient and showed a noticeable but nonsignificant reduction in *I*_max_ and AUC values, which may also reflect a broader variability observed across multiple experimental batches. Although we could not include any UNC79 variants previously established as LoF or GoF as reference points, our approach enabled us to create a functional baseline across multiple common variants. These demonstrated broadly WT-like behaviour, with only some displaying signs of mild LoF

**Figure 1.**
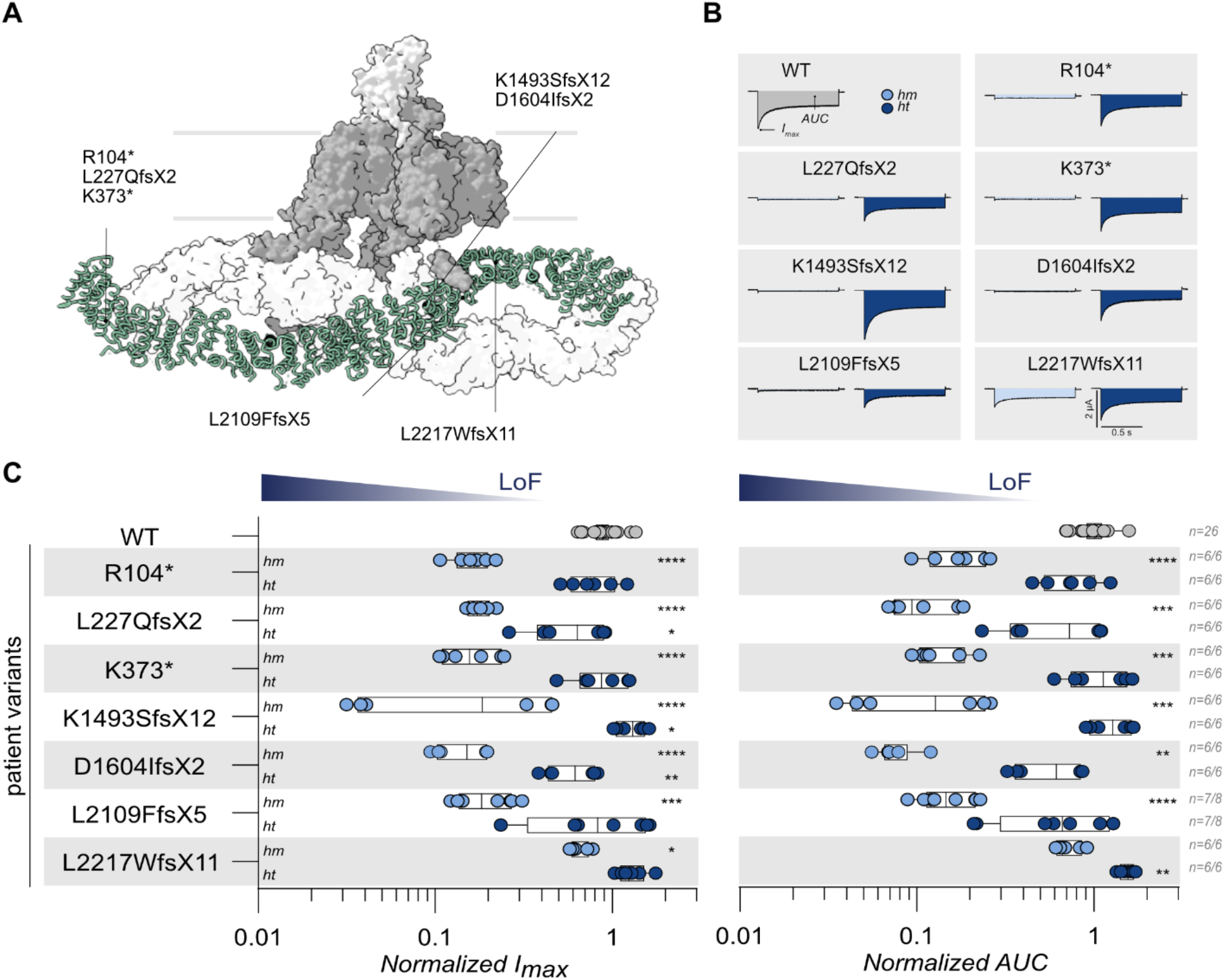
Functional characterization of UNC79 missense variants reveals WT-like phenotypes or moderate loss-of-function. (**A**) Structure of the NALCN channelosome (PDB 7SX3) showing NALCN (light grey), FAM155A (dark grey), UNC80 (white), and UNC79 (green, cartoon representation). UNC79 missense variants are annotated with arrows indicating their rough position and highlighted in red if their respective positions are structurally resolved. (**B**) Representative current traces of WT and UNC79 variants in response to a hyperpolarizing voltage pulse (0 to – 60 mV) in absence of Ca^2+^ and Mg^2+^. Maximal current (I_max_) is indicated on the WT trace, overall charge movement, quantified as area under the curve (AUC), is shown as colored fills. (**C**) I_max_ (left) and AUC (right) values, each normalized to WT of their respective batch. Box and whisker plots display the median, quartiles, and full data range. Statistical analyses were performed using one-way ANOVA followed by Dunnett’s multiple comparisons test against WT from the same recording day. n represents the number of recorded WTs and variants across two independent batches. *p<0.05, **p<0.01, ***p<0.001, ****p<0.0001. hm: homozygous, ht: heterozygous, cht: compound heterozygous.

The twelve patient-derived amino acids substitutions that we functionally tested (I370L, A719S, W843L, P889L, E912D, V936L, D1229G, M1349T, V1363L, L1502I, P1659L, S2374A) were broadly distributed throughout the UNC79 protein (see Fig. 1A), with most of them occurring in areas that are not resolved in any of the cryo-EM structures available to date. Testing of these patient variants was performed in homozygous (hm) condition for all variants, meaning that WT UNC79 was completely replaced with the respective variant, similarly to the common variants. Additionally, variants that were found to occur as compound-heterozygous (cht; R110C and P889L, I370L and D1229G, V936L and P1659L, V1363L, and L1502I, respectively) or heterozygous (ht; W843L, E912D, S2374A) in patients were also tested in these conditions by either replacing WT UNC79 with a 0.5+0.5 mixture of two variant mRNAs (cht) or a 0.5+0.5 mixture of WT and variant mRNAs (ht).

Overall, eight of the tested missense variants displayed *I*_max_ and AUC values indistinguishable from WT (see Fig. 1B-C), whereas the other four variants (I370L, D1229G, W843L, and E912D) displayed varying degrees of reductions in *I*_max_ and AUC values, indicating LoF. These phenotypes ranged from relatively mild (around 30 % reduced *I*_max_ and AUC for e.g. I370L) to moderate (70 % reduced *I*_max_ and AUC on average for e.g. W843L). All tested compound-heterozygous conditions exhibited *I*_max_ and AUC values intermediate to those of the corresponding homozygous variants, resembling a mixture of the two. Heterozygous variants similarly showed *I*_max_ and AUC values between the respective homozygous variant and WT. This indicates that either both variants (cht) or both variant and WT (ht) contribute to channelosome function roughly evenly, with neither variant nor WT displaying signs of dominant behaviour. To determine if *UNC79* missense variants affect other aspects of NALCN channelosome function beyond *I*_max_ and AUC, we also assessed two additional parameters, similar to a recent study on NALCN patient variants^14^: I) the ratio between steady-state and instantaneous currents in response to a voltage step to – 60 mV (*I*_ss_/*I*_inst_ Ratio) and II) the ratio of *I*_max_ in the presence and absence of extracellular Ca^2+^ and Mg^2+^ (+/-Ca^2+^/Mg^2+^ Ratio). However, we did not observe any major changes in those parameters for either common or missense variants (see Supplementary Fig. 1).

Furthermore, we noticed that two of the missense variants with WT-like function (L1502I, P1659L) were situated within the same large, unresolved region of UNC79 (positions 1437-2014 in PDB 7SX3). To test if this structurally unresolved region is relevant for function, we generated an UNC79 construct (UNC79 Δ14) in which positions 1437-2014 were replaced with a short flexible linker sequence (GGSGGSG) and tested its function similarly to the *UNC79* missense variants. Interestingly, UNC79 Δ14 retained functional activity, and appeared to display a GoF phenotype (see Supplementary Fig. 2). This suggests that positions 1437-2014 of UNC79 are not strictly required for function of the NALCN channelosome, but may instead play a modulatory role, at least under heterologous expression.

In summary, missense variants either displayed mild-to-moderate LoF or WT-like function, with neither variants nor WT exhibiting dominant phenotypes in heterozygous or compound-heterozygous conditions. While this relatively limited functional impact differs notably from most patient-derived *NALCN* variants, it is in line with observations from IHPRF2-associated *UNC80* missense variants, which were found to display WT-like function when tested in *Xenopus laevis* oocytes.^3^

#### UNC79 truncating variants lead to loss-of-function unless most of the protein is retained

We also characterized a set of two nonsense (R104*, K373*) and five frame shift variants (L227QfsX2, K1493SfsX12, D1604IfsX2, L2109FfsX5, L2217WfsX11), all of which introduce premature stop codons that ultimately lead to truncation of the UNC79 protein (see Fig. 2A). Two of these variants (L227QfsX2 and L2217WfsX11) had previously been reported,^15^ but not been functionally characterized. We tested all of these variants in homozygous (hm), as well as in heterozygous (ht) condition, since all of them were found to occur heterozygously in patients. In a homozygous scenario, all truncating variants except L2217WfsX11 displayed a strong LoF with, on average, only around 10 % of *I*_max_ and AUC remaining compared to WT (see Fig. 2B-C). This is in line with the notion that most of the UNC79 protein is missing because of these truncations, leading to a non-functional channelosome. By contrast, L2217WfsX11 was functional and exhibited WT-like *I*_max_ and even slightly increased AUC values. This is likely due to the truncation occurring relatively close to the C-terminus of UNC79, meaning that most of the protein is retained. In fact, the only major element of UNC79 truncated by the L2217WfsX11 variant is the C-N interaction interface with UNC80, which a previous study has shown to only result in a minor decrease in NALCN channelosome function.^3^ When tested in heterozygous condition most variants displayed WT-like function, with only L227QfsX2 and D1604IfsX2 showing a significant decrease in *I*_max_. This might indicate that one WT allele is sufficient to retain the majority of NALCN channelosome function, or may represent a limitation of *Xenopus laevis* oocytes as a heterologous model system for functional interrogation of *UNC79* variants.

**Figure 2.**
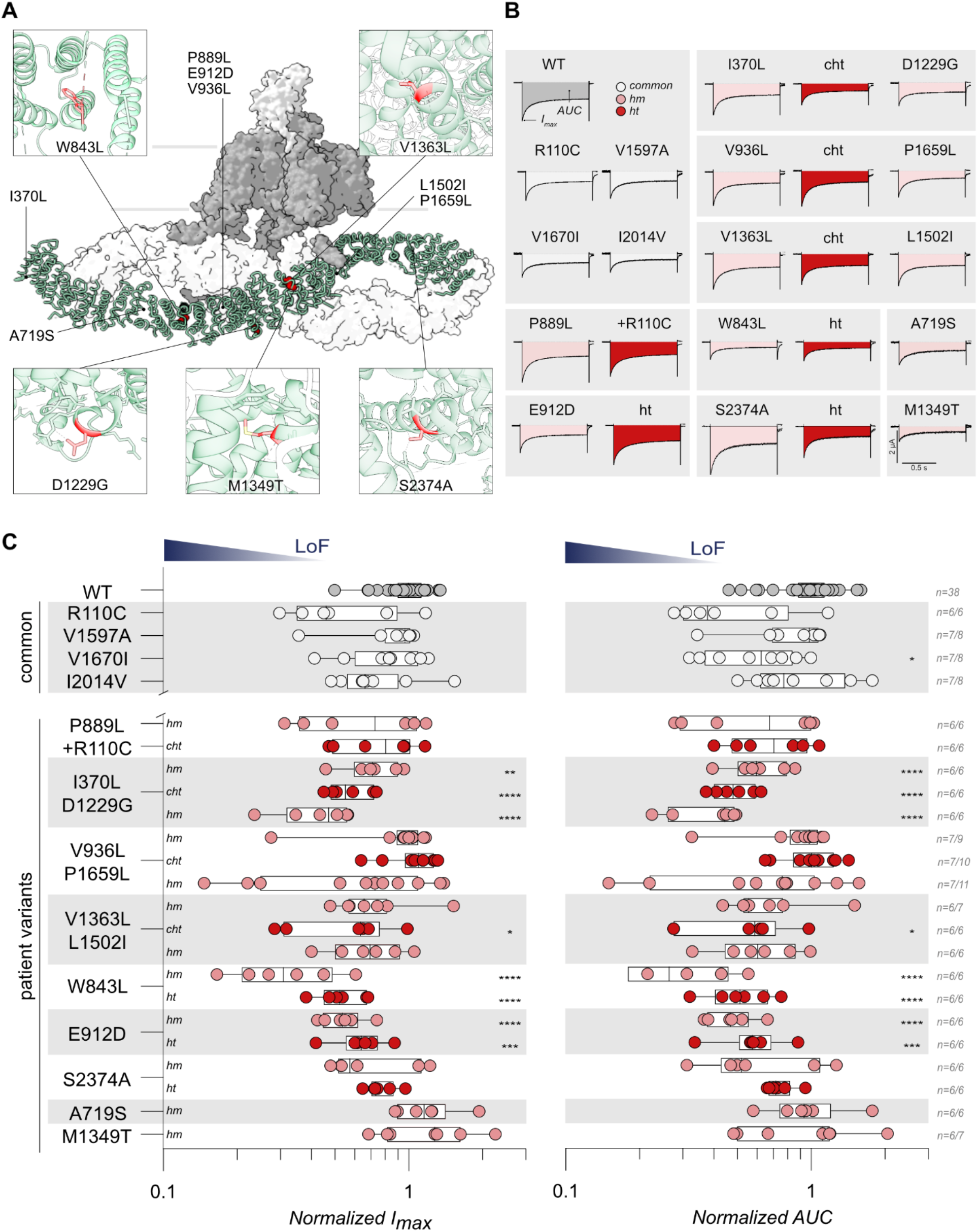
Functional characterization of UNC79 nonsense and frameshift variants reveals loss-of-function, unless most of the UNC79 protein is retained. (**A**) Structure of the NALCN channelosome (PDB 7SX3) showing NALCN (light grey), FAM155A (dark grey), UNC80 (white), and UNC79 (green, cartoon representation). UNC79 nonsense and frame shift variants are annotated with arrows indicating their rough position. (**B**) Representative current traces of WT and UNC79 variants in response to a hyperpolarizing voltage pulse (0 to – 60 mV) in absence of Ca2+ and Mg2+. Maximal current (Imax) is indicated on the WT trace, overall charge movement, quantified as area under the curve (AUC), is shown as colored fills. (**C**) Imax (left) and AUC (right) values, each normalized to WT of their respective batch. Box and whisker plots display the median, quartiles, and full data range. Statistical analyses were performed using one-way ANOVA followed by Dunnett’s multiple comparisons test against WT from the same recording day. n represents the number of recorded WTs and variants across two independent batches. *p<0.05, **p<0.01, ***p<0.001, ****p<0.0001. hm: homozygous, ht: heterozygous, cht: compound heterozygous.

### Computational results

In agreement with their population frequency and their WT-like behaviour in the functional studies, most (7/8) of the missense variants that excluded from table 1 were predicted non-deleterious by two or more prediction tools (A719S: (gnomAD:270/1613948 AF:1.673e-4, CADD: 24.6, ClinPred: 0.1024, REVEL: 0.306, ClinVar: VUS ID: 2454832); P889L (2/1614076, AF:1.239e-6, CADD: 24.2, ClinPred: 0.973, REVEL: 0.260, ClinVar ID: 2351545 VUS); V936L (not in gnomAD, CADD: 16.25, ClinPred: 0.205, REVEL: 0.046, not in ClinVar); M1349T (not in gnomAD, CADD: 25.0, ClinPred: 0.9620, REVEL: 0.444, not in ClinVar); V1363L (not in gnomAD, CADD:34, ClinPred: 0.8457, REVEL:0.224, not in ClinVar); L1502I (gnomAD: 2/1614056 AF: 0.12392e-5, CADD: 24.8, REVEL: 0.205, not in ClinVar); P1659L (gnomAD: 14/ 1614038 AF: 0.8674e-5, CADD: 8.98, REVEL: 0.100, VUS in ClinVar); S2374A (gnomAD: 1/1614024 AF:6.196e-7, CADD: 23.5, REVEL: 0.066, not in ClinVar)).

### Patients and characteristics of the overall cohort

In the following phenotypical analysis, we only compared clinical information from patients carrying *UNC79* variants that either considerably reduced NALCN channelosome function based on electrophysiological analyses or those with heterozygous presumed LoF variants. Therefore, the following analysis is based on 22 patients with presumed UNC79-encephalopathy (Table 1). The median age of the 22 individuals (11 males and 11 females; five adults) was 14 years (ranging from 2 years to 50 years). Three sibling pairs affected by the condition were identified, comprising one pair of male twins born to unaffected parents, one sibling pair born to unaffected parents, and one pair of sisters born to an affected mother with intellectual disability. Parental testing was not performed for one of the families, whereas parental testing was conducted for another family and did not identify the *UNC79* variant. Among the 22 patients, 21 carried heterozygous variants in *UNC79*, while one patient harbored two missense variants in compound heterozygous state. Of the heterozygous variants, 17 were truncating (including 14 unique frameshift or nonsense variants of which three were recurrent variants identified in sibling pairs), one was a canonical splice-site variant, one was an intragenic copy number variant (an out-of-frame duplication of exons 12 to 26), and four were missense variants (including the two variants found in the compound heterozygous case). All the variants were identified in exons present in a biologically relevant transcripts expressed in the brain according to https://www.gtexportal.org/home/gene/UNC79/exonExpressionTab. Regarding inheritance, the heterozygous variants occurred *de novo* in 10 patients, while they were inherited from an affected parent in one case and from parents with unknown health status in two cases. In seven cases, inheritance could not be determined due to the unavailability of parental samples. The compound heterozygous variants were inherited in trans from apparently healthy heterozygous parents. In general, all variants identified in our cohort were either absent or extremely rare in the gnomAD database. Results from *in silico* prediction tools are also provided in Table 1, and an overview of the variants is provided in Fig. 1 and 2. A summary of the clinical features is provided in Table 1.

#### Neurodevelopmental outcomes

Early abnormal childhood development was reported in all patients (Table 1). Age of first developmental concern was reported in 18 patients, and the median age was 18.5 months (range from birth to 8 years). Information on gross-motor milestones was reported in 15 patients. Based on six patients who reported the age at independent sitting, the median age was 8.5 months (range of 6.5-10 months). The median age of independent walking was reported to be at an age of 15.5 months among 15 patients (range 13–24 months). Amongst these, five patients experienced mild delays in motor function, while one patient never learned to walk independently and another patient experienced a significant regression at age 5-10, losing the ability to walk and becoming wheelchair-bound. ID was reported in 14 patients. Assessment was based on formal neuropsychological assessment in five patients with a median score of 71 (range 47–105). For the remainder, classification was based on clinical impression. ID or global developmental impairment was reported in 15 patients; unclassified (n=6), mild (n=7), moderate-severe (n=6), severe-profound (n=2) (Table 1). Developmental delay was reported in 15 patients: speech delay was prevalent, with first word production at a median of 18 months of life (range 9–30 months). Seven remained nonverbal and only four could communicate with sentences. Nine patients regressed, primarily on language, motor, or social skills; while this occurred frequently following seizure onset, one patient experienced a major motor and language regression in age range 6-10, losing previously acquired words.

Brain magnetic resonance imaging data were available for 13 patients and were reported as normal in nine patients. Structural brain abnormalities were observed in a subset of patients, including one who exhibited significant unilateral findings including left-sided hemiatrophy, left temporal and occipital cortical dysplasia, and left hippocampal sclerosis.

Additional neurological findings included ataxia (2/22) and brisk reflexes (1/22).

#### Seizures, epilepsy syndromes, and seizure outcomes

Seizures were reported in eight out of 22 patients (41%) (Table 1), but an epilepsy diagnosis was only established in seven, as one patient only experienced two seizures in the setting of fever when in the age range from 5-10. Time of seizure onset ranged from 15 months to 7.5 years (median 6 years old). Seven were female. Patients typically only had one seizure type, which included focal-onset hypomotor seizures (n=6), generalized tonic-clonic seizures with unknown-onset (n=3), focal to bilateral tonic-clonic seizures (n=2), unclassified seizures with impaired awareness (n=1) or epileptic spasms. One patient presented with multiple seizure types starting with epileptic spasms and later evolving into tonic, atonic, tonic-clonic, myoclonic, absence seizures as well as focal seizures with impaired awareness. Status epilepticus was reported in three patients, occurring in age ranges 0-5 and 6-10, respectively, in association with febrile illness. Five patients achieved seizure freedom, while three have ongoing seizures. Of the five seizure free patients, three are without ASM while two are on lamotrigine as monotherapy or in a combination with valproate. Four patients met the criteria for drug-resistant epilepsy but one patient eventually became seizure free and is currently without ongoing pharmacological treatment (Table 1). Fourteen patients were classified as having developmental encephalopathy without seizures, while four patients were classified as having ID+E. Single cases were identified as DEE, Self-limited Epilepsy with Centrotemporal Spikes or Infantile Epileptic Spasms Syndrome evolving into Lennox-Gastaut syndrome. Two patients could not be clearly classified into any specific syndrome (Table 1).

#### Behavioral and psychiatric outcomes

Behavioral and psychiatric issues were common (n=16) (Table 1). There were recurring themes affecting social interaction, such as stereotypies (n=7), anxiety (n=1) and grunting episodes (n=1). Eleven patients had a formal diagnosis of autism, two showed autistic features without a confirmed diagnosis, six showed no signs of autism, and data was missing for three children.

Autism spectrum disorder (ASD) or autistic traits were observed in 13, with stereotypic movements (e.g., hand-flapping) in seven. Attention deficit hyperactive disorder was diagnosed in five patients, and behavioral disturbances, including aggression (6/22) and sleep disturbances (6/22), were frequently reported. While one patient does not exhibit aggressive behavior or sleep disorders, the patient transitioned from a special needs school setting to a state of profound impairment following her regression.

#### Sleep

Abnormalities in sleep were observed in 6/22 patients (27%), who exhibited a range of difficulties (Table 1). The most reported difficulties were sleep-disordered breathing (n=5), difficulty in sleep initiation (n=2), and nocturnal awakenings (n=1).

#### Education, work, residence, and autonomy

Educational placement varied in relation to functional and cognitive capacity (Table 1). Six patients (6/22, 27%) attended mainstream school with support, and seven (7/22, 32%) were in specialist schooling programs. Two patients (2/22; 9%) received home schooling. One patient had not yet reached school age and had therefore not engaged in any formal education. One patient (age range 31-15) is non-ambulant, non-verbal, and requires a permanent feeding tube, representing the most significant loss of autonomy in the cohort following her regression.

#### Additional clinical features

Growth abnormalities were seen in several patients, including microcephaly (2/22, 9.5%) and short stature (2/21, 9.5%). Gastrointestinal comorbidities were common: Chronic constipation was observed in 5/22 (23%), gastroesophageal reflux disease in 4/22 (18%), feeding difficulties occurring within the first month of life was reported in 6/22 and a permanent feeding tube was inserted in 4/22. Recurrent weight loss and osteopenia were only reported once. Musculoskeletal abnormalities consisted of scoliosis and joint hyperextensibility in 2 patients (9.5%), respectively.

#### Tentative genotype-phenotype correlations

Although the small number of missense cases (n=3 in table 1, other cases excluded due to uncertainty about their functional and clinical significance) limits generalization, our data suggest a possible genotype–phenotype split: The patients with missense variants (3/22, 14%) generally exhibited milder phenotypes; notably, two achieved near-normal speech, only mild cognitive impairment, and normal motor development (2/2 and one unknown). In contrast, those with truncating or splice-site *UNC79* variants (19/22, 86%) more frequently showed delayed language (16/19) and motor development (5/19), moderate to profound cognitive impairment (11/19), and features of ASD (13/19). Overall, intellectual disability or global developmental delay was observed in 15 of 22 patients (68%), with severe-to-profound impairment occurring exclusively in individuals with truncating or splice-site variants. Behavioral and communication difficulties also appeared to correlate with variant types. Speech and language delay was present in 15 of 22 patients (68%), and seven individuals—all with truncating or splice-site variants—remained non-verbal at their most recent evaluation. Behavioral features, including ASD, were identified in 13 of 22 patients (59%) and were more frequent and severe among those with truncating variants.

The functional studies (see 3.1.) indicated that the disease mechanism is a LoF mechanism both for the missense and the truncating variants tested in the current study, however with a milder effect of the missense variants.

## Discussion

This study represents the second report of *UNC79*-related neurodevelopmental encephalopathy and describes the largest patient cohort reported to date. We identified 28 individuals with neurodevelopmental disorders carrying mono- or biallelic variants in *UNC79*. By using *in vitro* electrophysiological assays, we comprehensively interrogate the functional consequences of *UNC79* patient variants on NALCN channelosome activity and provide the first functional evidence for *UNC79* LoF variants. Integration of these functional data with *in silico* prediction approaches enabled classification of a subset of variants as likely pathogenic or pathogenic, thereby distinguishing disease-causing variants from likely benign background variation. Our analyses indicate that heterozygous LoF variants constitute the predominant disease mechanism, while also supporting biallelic missense variants as an alternative, albeit less frequent and possibly less pronounced, pathogenic mechanism. This variant stratification allowed us to focus on 22 individuals with likely pathogenic variants and to deliver a detailed clinical characterization of *UNC79*-related disease, thereby enabling deep phenotyping of this emerging neurodevelopmental encephalopathy.

### Functional characterization of UNC79 variants reveals mild LoF or WT-like phenotypes

Since functional testing of *UNC79* patient variants by TEVC had, to our knowledge, not previously been performed, we initially sought to validate our assay using commonly occurring variants, in line with ACMG guidelines. Although one of these common variants displayed minor reductions in AUC (V1670I), many of them displayed WT-like function across the different electrophysiological parameters we assessed, as would be expected for their frequent occurrence within the background population.

Proceeding to patient-derived *UNC79* variants, we selected a subset of the initially identified rare variants for functional testing, including twelve missense, two nonsense, and five frameshift variants that occurred either in a homozygous, compound-heterozygous (most missense variants), or heterozygous (all nonsense and frameshift variants) state in patients with a neurodevelopmental disease. Eight of the tested missense variants displayed WT-like function, whereas four displayed mild to moderate LoF (I370L, W843L, D1229G, and E912D), with neither variant nor WT displaying signs of dominant behaviour in heterozygous or compound-heterozygous scenarios. By contrast, most truncating variants displayed a near complete LoF when tested homozygously. The only exception to this was L2217WfsX11, which leaves most of UNC79 intact and showed WT-like function. When testing the truncating variants heterozygously, as they occur in patients, they displayed either a mild LoF (L227QfsX2 and D1604IfsX2) or were consistent with WT function.

Compared with previous oocytes studies, our findings for *UNC79* missense variants largely align with the previous characterization of a small set of *UNC80* missense variants in *Xenopus laevis* oocytes, all of which displayed WT-like function.^3^ By contrast, most missense variants in NALCN cluster around the pore domain of the channel and have been found to primarily cause GoF,^1,3,13,14^ presumably by destabilizing the closed state of the channel,^3^ although there may be exceptions.^13^

We did not observe any clustering of variants in specific regions of UNC79, although this may be due to the low number of variants relative to the large size of the protein. Similarly, the mechanism by which at least some missense variants lead to LoF is unclear, as conclusive structure-function relationships have not been established for most of the UNC79 protein. The only exceptions are the interfaces with UNC80 and NALCN, and while no variants have been found to occur within these interfaces, it is again unclear whether this represents an actual depletion of variants due to functional relevance or is simply due to the overall low number of variants found to date. Additionally, the positions of many missense variants are not resolved in any of the currently available cryo-EM structures, further limiting our mechanistic insight.

The LoF phenotypes observed with nonsense and frameshift variants in biallelic scenarios are more straight-forward to rationalize from a structural perspective. Most of these truncate UNC79 before the functionally crucial interface with the DI-DII-linker of NALCN around position 2100, hence likely leading to assembly of a non-functional channelosome or misfolding and degradation.^3–5^ Only one of the functionally tested UNC79 frameshift variant, L2217WfsX11, leaves this interface intact and truncates only the last interface with UNC80, which has previously been shown to not be required for channelosome function.^3,5^ These results are again broadly in line with *in vitro* electrophysiological results obtained previously with UNC80 truncations.^3^ However, as discussed in the below section, the nonsense mediated decay (NMD) mechanism is bypassed in the current *in vitro* model and therefore the LoF effect may be more pronounced for all the truncating variants in patients. Although, it remains unclear why most UNC79 nonsense and frameshift variants do not show signs of pronounced LoF when mimicking the heterozygous condition found in the patients, it may simply reflect discrepancies between the model system and the endogenous situation in patients. Of note, this finding mirrors a previous study that found no evidence for LoF phenotype by a presumably disease-causing UNC80 truncation variant in a heterologous expression system, although mice carrying the same variant were not viable.^32^

The mild functional impact of most *UNC79* variants might be partially explained by identification and selection of the variants. Namely, while all were found in patients with the non-specific phenotype neurodevelopmental disorder, some of the variants may simply not be causative for this disorder and would present WT-like function. Beyond this, there are multiple technical reasons why TEVC in *Xenopus laevis* oocytes may underestimate the functional impact of *UNC79* variants: Firstly, this assay may be unable to reveal effects on aspects of the NALCN channelosome other than its immediate function as an ion channel. One example would be effects on cellular localization, which might drastically alter channelosome function in neurons. Indeed, disruption of dendritic localization has previously been implied for a truncating *UNC80* variant found in patients.^33,34^ Altered or missing functional regulation of the channelosome would be another possible example: while regulatory protein-protein interactions involving the UNCs have not been conclusively established, many regulatory proteins present in neurons are likely to be absent in oocytes. If a variant was to disrupt a regulatory interaction rather than channelosome function itself, we may be unable to observe this in oocytes. This is potentially illustrated by our observation that deleting the large unresolved region of positions 1437-2014 (UNC79 Δ14) not only leaves function of the channelosome intact but leads to a notable GoF. This implies that, at least in oocytes, this region is not strictly required for function, but may rather play a modulatory role, although the nature of this modulation is currently unclear. Secondly, variant expression is achieved by directly injecting oocytes with mRNA, meaning that regulation on the DNA and mRNA level, such as nonsense-mediated decay, is effectively skipped or at least not reflected *in vivo* situations. Nonsense and frameshift variants that result in premature termination codons before the 3′-most 55 nucleotides of the final exon are expected to introduce nonsense-mediated decay (NMD) and thereby elimination of the mRNAs.^35^ Therefore, studying protein truncating variants in an *in vitro* model where NMD is not active may not reflect the endogenous situation and may underestimate the pathogenic effect of the genetic variant. This is likely to be relevant for all truncating variants, as even the one most downstream (L2217WfsX11) is located in exon 49 out of 52 exons (NM_001395159.1), meaning that all the protein truncating variants in the current study are expected to induce NMD,^36,37^ which would in turn lead to a more pronounced LoF in a patient. NMD is also shown to be a gene expression regulation mechanism for some genes, and in this case bypassing of the NMD mechanism, would lead to gene overexpression,^35,38^ which would most likely obscure the effect of both missense and truncating variants in a functional study. Related to this point, we assume relative expression levels of WT and variant to be equal based on the 1+1 mixtures of mRNA were injected into oocytes but cannot exclude the possibility that these may vary. Lastly, experiments with oocytes are conducted at room temperature, notably lower than human body temperature, which may be more permissive towards mildly destabilizing variants that would lead to misfolding and degradation at higher temperatures.

Overall, TEVC in *Xenopus laevis* oocytes has previously been shown to be a powerful tool in distinguishing functional phenotypes of patient-derived *NALCN* variants.^12,14^ Our findings with U*NC79* variants indicate that the insights gained from this assay are subject to technical limitations and, similar to *UNC80* variants, could thus imply more complex mechanisms linking *UNC79* variants to disease.

### The UNC79 phenotypic spectrum within the NALCN channelosome

Our cohort demonstrates that *UNC79*-related neurodevelopmental disease shares core features with other NALCN channelosome disorders, including hypotonia, developmental delay, intellectual disability, epilepsy, and sleep disturbances. The clinical presentation is generally milder and more variable than that observed in CLIFAHDD and IHPRF1/2. However, our findings extend the known phenotypical spectrum, encompassing not only a mild-to-moderate cognitive and developmental impairment, but also a profound global developmental deficit and severe epilepsy syndromes such as Epileptic Spasms Syndrome and Lennox-Gastaut syndrome. Notably, genotype–phenotype analyses suggested that the type of *UNC79* variant may influence disease severity: children carrying missense variants often exhibited relatively mild courses, in some cases achieving near-normal speech and motor development, whereas truncating variants were associated with more pronounced developmental delay, cognitive impairment, and autism spectrum features. This distinction aligns with functional data, in which missense variants typically display WT–like or mildly reduced NALCN channelosome activity, while truncating variants cause substantial LoF. By contrast, CLIFAHDD is dominated by *de novo* gain-of-function *NALCN* variants and characterized by congenital contractures and episodic ataxia, whereas IHPRF1/2 is caused by biallelic LoF variants in *NALCN* or *UNC80* and frequently manifests with severe epilepsy and failure to thrive. Together, these observations highlight a gradient of phenotypic severity across the NALCN channelosome, in which the type and zygosity of the underlying variant modulate both functional impact and clinical outcome, with *UNC79* haploinsufficiency resulting in an intermediate, variably penetrant neurodevelopmental phenotype.

### Broader implications of the findings

Our findings have direct implications for the diagnostic evaluation of patients with neurodevelopmental disorders. Given the high prevalence of heterozygous truncating variants and the limited functional impact of many missense variants, functional validation emerges as a critical complement to *in silico* prediction for accurate variant classification in *UNC79*. Future studies should extend electrophysiological analyses to neuronal systems and patient-derived models to capture regulatory mechanisms not accessible in heterologous expression systems. Moreover, longitudinal studies of larger cohorts will be essential to refine genotype–phenotype correlations, assess penetrance, and determine modifiers of disease severity. Finally, positioning *UNC79*-related disease within the broader NALCN channelosome spectrum raises the possibility that shared downstream mechanisms of altered neuronal excitability may represent convergent therapeutic targets across these disorders.

### Conclusions

In this study, we reported on the currently largest cohort of patients with *UNC79*-related neurodevelopmental encephalopathy and provided the first functional characterization of *UNC79* patient variants by means of *in vitro* electrophysiology.

We utilized a two-electrode voltage-clamp assay in *Xenopus laevis* oocytes that has previously been applied to NALCN variants,^14^ and used UNC79 variants commonly found in the general population to establish a functional baseline. Applying this assay to patient variants, we found that *UNC79* missense variants either displayed mild to moderate LoF phenotypes or activity indistinguishable from WT. Truncating *UNC79* variants, by contrast, lead to pronounced LoF unless either most of the UNC79 protein was retained or the variants were co-expressed with WT in a quasi-heterozygous condition. These relatively mild effects in *in vitro* functional assays mirror previous findings from *UNC80* patient variants^3^ and may imply a more complex mechanism linking *UNC79* variants to disease, beyond disrupting function of the NALCN channelosome as an ion channel.

Clinically, *UNC79*-related neurodevelopmental disorder presents as a variably penetrant encephalopathy characterized by universal early developmental abnormalities, intellectual disability or global developmental impairment in the majority, a high frequency of autism spectrum disorder or autistic traits, and epilepsy in approximately one third of patients; with truncating variants consistently associated with more severe cognitive, behavioral, and language outcomes than missense variants.

## Data Availability

All data produced in the present study are available upon reasonable request to the authors

## Data availability

Table 1 and de-identified data will be made available to those eligible per request to the corresponding authors.

## Acknowledgements

We thank the family and caregivers for participating in this study. This publication has been supported by European Reference Network on rare and complex epilepsies (Epi-CARE) and Rare Congenital Malformations and Rare Intellectual Disability (ERN-ITHACA). ERN-ITHACA is funded by the European Union, under the grant agreement N°101156387.

## Author Contributions

Conceptualization: AB, SAP; Data curation: all authors; Formal analysis: NJ, HH, ASP; Investigation: NJ, HH, ASP; Methodology: NJ, HH, SAP; Supervision: HH, SAP, AB; Visualization: NJ, HH; Writing – original draft: HH, IAI; Writing – review and editing: all authors.

## Ethical declaration

We confirm that we have read the Journal’s position on issues involved in ethical publication and affirm that this report is consistent with those guidelines. The study complies with the principles laid out in the Declaration of Helsinki. The authors consented to each adult using research protocols approved by their local human research ethics committees. Written informed consent was obtained from the legal guardians.

---

**Supplementary Figure 1.**
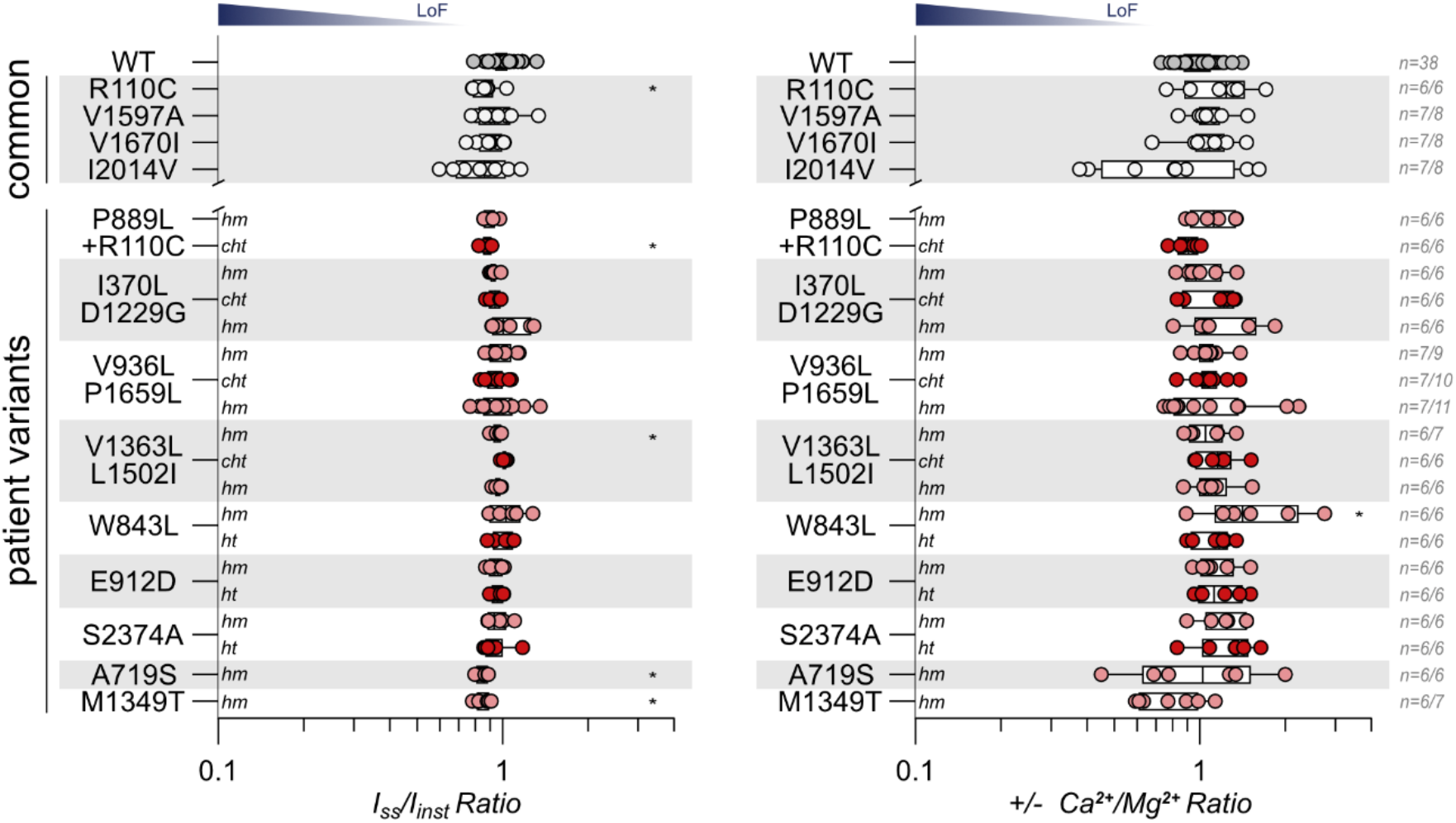
Additional functional parameters are mostly unaffected by UNC79 missense variants. I_ss_/I_inst_ (left) and +/- Ca^2+^/Mg^2+^ Ratio (right) of variants shown in Fig1, each normalized to WT of their respective batch. Box and whisker plots display the median, quartiles, and full data range. Statistical analyses were performed using one-way ANOVA followed by Dunnett’s multiple comparisons test against WT from the same recording day. n represents the number of recordings for WT recorded on the same day and each variant. *p<0.05. hm: homozygous, ht: heterozygous, cht: compound heterozygous.

**Supplementary Figure 2.**
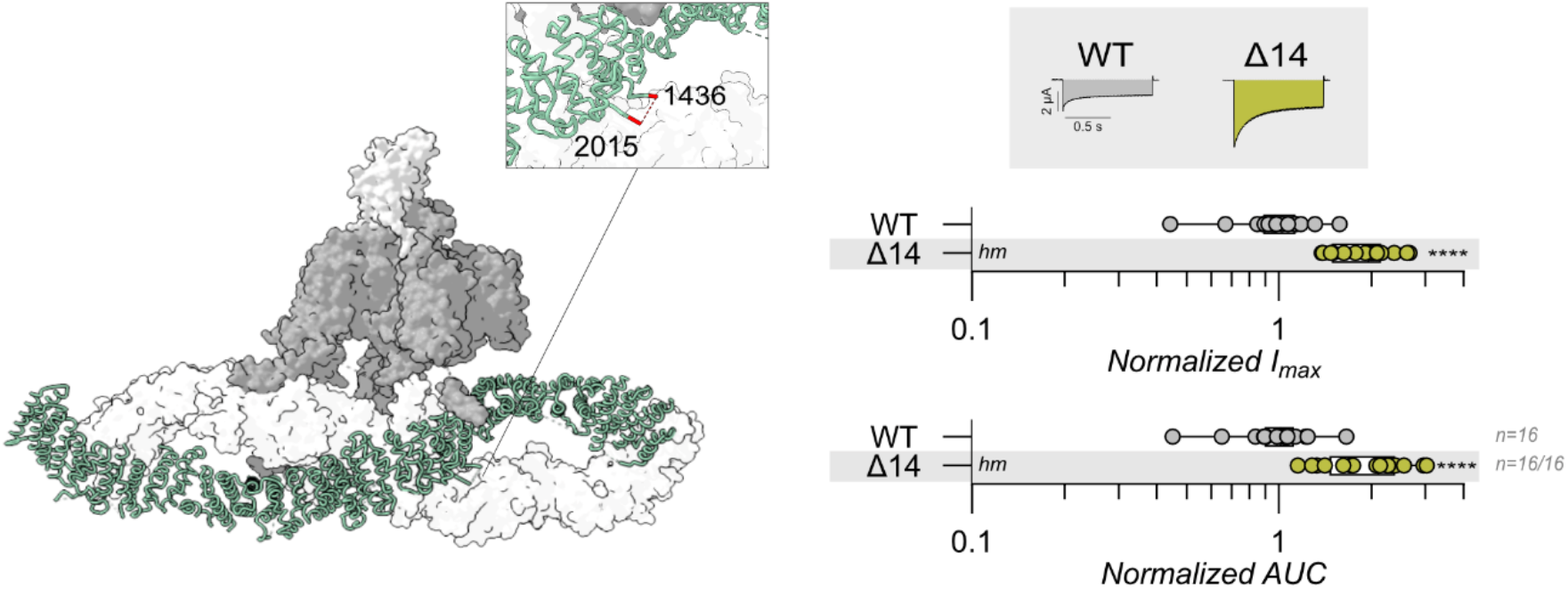
Deletion of a large unresolved region within UNC79 leads to gain-of-function. (**A**) Structure of the NALCN channelosome (PDB 7SX3) showing NALCN (light grey), FAM155A (dark grey), UNC80 (white), and UNC79 (green, cartoon representation). The residues adjacent to the unresolved region (positions 1437-2014) are highlighted in red. For the construct Δ14, positions 1437-2014 have been replaced with a flexible linker sequence (GGSGGSG). (**B**) Representative current traces of WT and UNC79 Δ14 in response to a hyperpolarizing voltage pulse (0 to – 60 mV) in absence of Ca^2+^ and Mg^2+^. (**C**) I_max_ (left) and AUC (right) values, each normalized to WT of their respective batch. Box and whisker plots display the median, quartiles, and full data range. Statistical analyses were performed using an unpaired t-test. n represents the number of recordings for each Δ14 and for WT recorded on the same day. ****p<0.0001.

